# Leveraging Pleiotropy to Improve Polygenic Risk Prediction of Dyslipidemia in African Ancestry Populations

**DOI:** 10.64898/2026.12.01.26369450

**Authors:** Knightess Oyibo, Michael Zhong, Clement Adebamowo, Ananyo Choudhury, Segun Fatumo, Scott Hazelhurst, Braxton D. Mitchell, Karlijn A.C. Meeks, Michele Ramsay, Yuji Zhang, Sally N. Adebamowo

## Abstract

**Background:** Polygenic risk scores (PRS) for lipid traits often perform less well in non-European populations. Because lipid traits share genetic determinants, incorporating pleiotropic effects may improve prediction of clinically defined dyslipidemia in African-ancestry populations.

**Methods:** In a cross-sectional genetic prediction study, we meta-analyzed genome-wide association study (GWAS) summary statistics for high-density lipoprotein cholesterol (HDL-C), low-density lipoprotein cholesterol (LDL-C), triglycerides (TG), and total cholesterol (TC) from 3 African-ancestry cohorts: ACCME (n=10,872), AWI-Gen (n=9,712), and the Uganda Genome Resource (UGR; n=4,746). Trait-specific PRSs were constructed using PRSice-2 and integrated with PRSmix+ to generate a multi-lipid PRS. Dyslipidemia was defined according to National Cholesterol Education Program Adult Treatment Panel III criteria. Performance was evaluated in African-ancestry participants from UK Biobank (n=6,750) using logistic regression adjusted for age, sex, age squared, and 5 ancestry principal components. Predictive performance was quantified using incremental R².

**Results:** The multi-lipid PRS had the highest observed R² among the scores evaluated, explaining 7.6% of dyslipidemia variance (R²=0.076, 95% CI, 0.047–0.104; P=2×10⁻⁷), compared with 6.1% for the best-performing TC PRS (R²=0.061, 95% CI, 0.035–0.087; P=4×10⁻⁶), representing a 24.6% relative improvement. LDL-C and TG PRSs explained 4.9% and 1.4% of variance, respectively. The HDL-C PRS was not significantly associated with dyslipidemia (R²=0.003, 95% CI, −0.003 to 0.009; P=0.347).

**Conclusions:** Integrating pleiotropic genetic effects across lipid traits modestly improved genomic prediction of dyslipidemia in African-ancestry populations. This approach could enhance early identification of individuals at elevated cardiovascular risk and inform precision prevention strategies tailored to diverse populations.

## Introduction

Dyslipidemia is a major modifiable risk factor for cardiovascular disease, which remains a leading cause of morbidity and mortality worldwide.^1,2^ Despite the widespread use of clinical lipid measurements and guideline-based diagnostic thresholds,^3^ many individuals who go on to develop cardiovascular disease are not identified as high risk early enough, and the performance of commonly used cardiovascular risk estimation approaches can differ across ancestry groups even when risk profile factors are identical.^4,5^ Studies in the United States have reported lower triglyceride (TG) and higher high-density lipoprotein cholesterol (HDL-C) concentrations in Black adults than in White adults, despite higher cardiovascular disease (CVD) mortality.^6,7^ These apparently favorable lipid concentrations may not fully capture cardiovascular risk, supporting the investigation of complementary genomic approaches to improve early identification of inherited susceptibility to dyslipidemia in African ancestry populations.^5^

Polygenic risk scores (PRS), which aggregate the effects of many common genetic variants across the genome, have emerged as a promising strategy for quantifying inherited susceptibility to lipid traits.^8,9^ In predominantly European-ancestry populations, PRS for lipid phenotypes explain a meaningful proportion of interindividual variability, and individuals at the extreme tails of the PRS distribution can exhibit risk comparable to that associated with rare monogenic conditions such as familial hypercholesterolemia.^8^ However, the predictive performance of PRS is substantially attenuated in non-European populations, particularly in individuals of African ancestry.^10,11^ This reduction is driven by the underrepresentation of African-ancestry populations in genome-wide association studies, as well as differences in linkage disequilibrium structure, allele frequencies, and genetic architecture across ancestries.^11^

Recent studies have shown that ancestry-aligned discovery GWAS can improve lipid-trait PRS performance in African-ancestry populations compared with European-derived scores.^12–14^ However, even ancestry-matched PRS explain a modest proportion of lipid-traits variance and their performance across African and African-diaspora populations.^12,14,15^ These findings motivate evaluation of multi-trait approaches that leverage shared genetic effects across lipid traits.^16^

Blood lipid traits, including high-density lipoprotein cholesterol (HDL-C), low-density lipoprotein cholesterol (LDL-C), triglycerides (TG), and total cholesterol (TC), are biologically correlated and share substantial genetic architecture.^17,18^ Numerous loci exert pleiotropic effects across multiple lipid fractions, and large-scale genome-wide association studies have identified extensive overlap in the genetic determinants of lipid traits..^9,17,19^ This shared architecture provides a rationale for integrating information across lipid traits to improve genetic prediction, particularly when individual-trait discovery sample sizes are limited.

Methodological advances in multi-trait and pleiotropy-informed modeling have shown that leveraging correlated traits can increase the variance explained by PRS relative to single-trait approaches.^15,20^ While such methods have been applied primarily in European and East Asian populations, their use for dyslipidemia prediction in African-ancestry populations remains limited.^10,12^ Prior African-ancestry studies have largely evaluated prediction of individual lipid traits rather than clinically defined dyslipidemia as a binary outcome.^12,13^ A dyslipidemia outcome defined according to Adult Treatment Panel III criteria provides a guideline-based clinical classification.^4^ Integrating pleiotropic genetic effects across multiple lipid traits into a unified score could therefore provide a biologically grounded strategy to enhance genomic prediction beyond what is achievable with trait-specific PRS alone.

In this study, we evaluated whether integrating pleiotropic genetic effects across lipid traits improves genomic prediction of dyslipidemia in African-ancestry populations. Using GWAS summary statistics for HDL-C, LDL-C, TG, and TC from three African-ancestry cohorts, we constructed single-trait and multi-trait PRS and assessed their performance for predicting dyslipidemia in African-ancestry participants from the UK Biobank. By directly comparing single-trait and pleiotropy-informed multi-trait PRS, this work assesses the extent to which shared genetic architecture across lipid traits can be leveraged to improve dyslipidemia risk prediction in underrepresented populations.

## Methods

### Study population and design

The study included three discovery cohorts recruited in continental Africa and a target cohort comprising African-ancestry participants recruited in the United Kingdom (UK) through the UK Biobank. The discovery cohorts were the African Collaborative Center for Microbiome and Genomic Research (ACCME) in Nigeria^21^ the Africa Wits-INDEPTH partnership for Genomic Studies (AWI-Gen) in Burkina Faso, Ghana, Kenya, and South Africa,^22^ and the Ugandan Genome Resource (UGR),^23^ which contributed data for GWAS and subsequent meta-analyses. Together, these cohorts span six countries across western, eastern, and southern Africa. While the fourth cohort, the UK Biobank African- ancestry, subset (UKB-AFR)^24^ was used for PRS model tuning and evaluation. Participants were divided into a test set and a validation set in a 75/25 ratio. **Figure 1** illustrates the study design and workflow.

**Figure 1.**
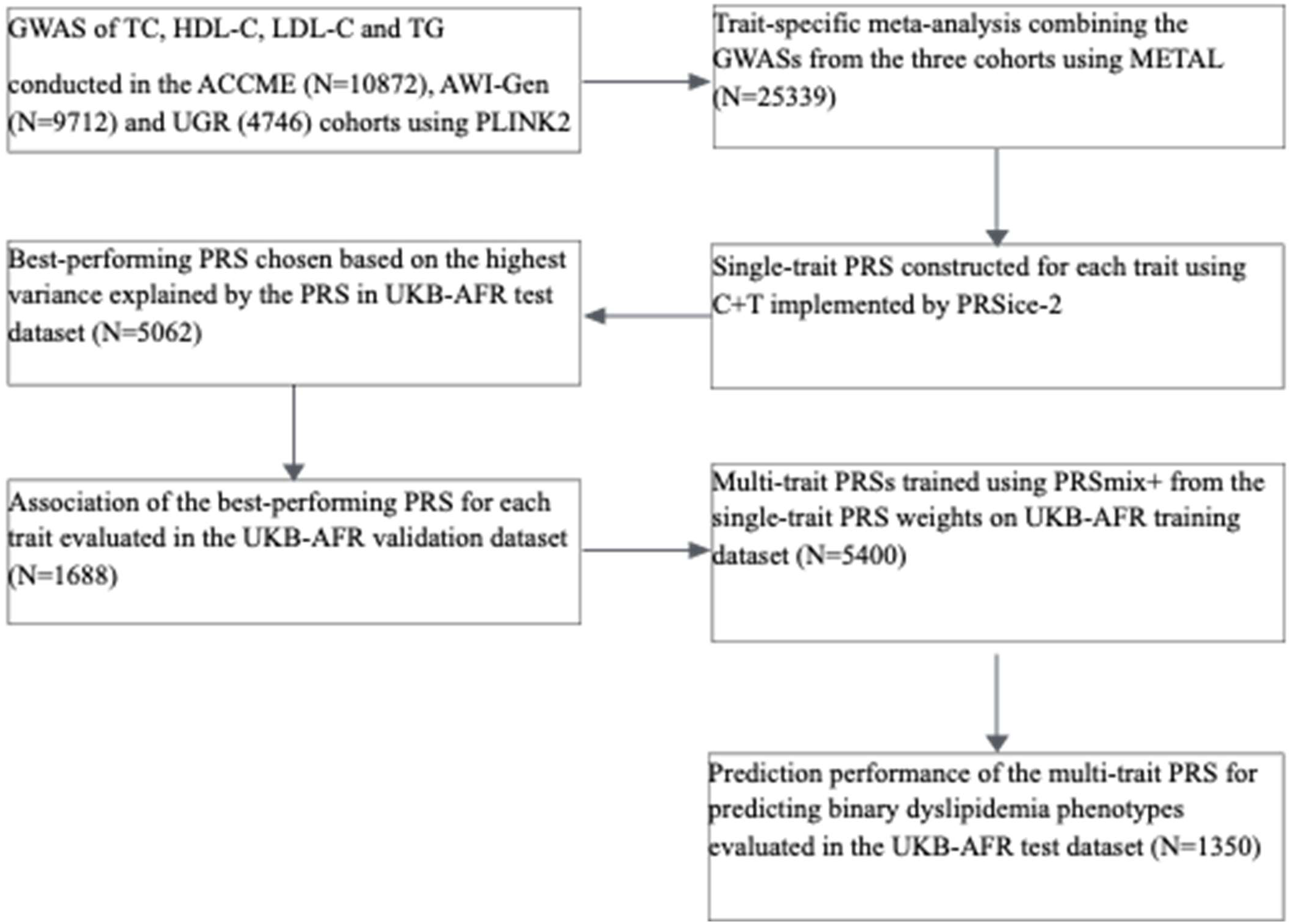
Study design and analytic workflow

### Quality control and pre-processing

Standard quality control (QC) procedures were applied to the ACCME, AWI-Gen, and Uganda genotype data using PLINK 2.0,^25^ before conducting GWAS. All data had been imputed using the TOPMed-r3 reference panel.^26^ The following criteria were used for SNP filtering: minor allele frequency (MAF) <1%, genotype call rate <99% and Hardy–Weinberg *p* value <1×10⁻⁶. Sample exclusion criteria included excessive heterozygosity, call rate <99% and close relatedness, which was addressed using GreedyRelated, ^27^ to minimize sample removal. King robust kinship estimator (computed with PLINK2 –make-king-table) with a threshold of 0.0884 (excluding 1st and 2nd degree relatives) was the measure for relatedness. All analyzed lipid phenotypes were normalized by applying a rank-based inverse normal transformation using the RankNorm function in the R package RNOmni.^28^

### GWAS and meta-analysis

The association analysis was performed using PLINK2 —glm.^25^ The analysis was adjusted for age, sex (where appropriate), and the first five genetic principal components (PC1–PC5). The following lipid phenotypes were analyzed for association with genotypes in the ACCME, AWI-Gen, and Uganda cohorts: TC, LDL-C, HDL-C and TG. Associations achieving a p-value <5 × 10⁻⁸ were considered genome-wide significant. To enhance statistical power and identify shared associated variants, a meta-analysis of the GWAS summary statistics was conducted across the three cohorts for each lipid. A fixed-effects meta-analysis was performed using METAL^29^ with the STDERR scheme, which combines study-specific effect estimates using inverse-variance weights (1/SE²) to calculate pooled effect estimates, standard errors, and p values.

### Single-trait polygenic score construction

Single-trait Polygenic Scores (PRS) were constructed using PRSice-2.^30^ The metal-analyzed GWAS summary statistics served as the base data, while the UKB-AFR test genotype data were used as the target data for model training. To optimize the models, 16 candidate PRS models were generated for each lipid trait using the UKB-AFR Test cohort. This was achieved by testing multiple r^2^ thresholds (0.1, 0.2, 0.3, 0.4, 0.5, 0.6, 0.7, and 0.8) in combination with two clumping distances (100kb and 250 kb). The specific SNPs included in the final PRS were output using the --print-snp flag after clumping. Model selection was based on the highest discriminative accuracy, defined by the maximal R² in a logistic regression model. This regression was adjusted for sex, age, age-squared, and the first five principal components (PCs) of ancestry. The performance of the best selected PRS model was subsequently evaluated for phenotype prediction in the UKB-AFR Validation cohort. Prediction accuracy was quantified as incremental R², which represents the difference in R² between a model including the PRS and covariates (age, age-squared, sex, and 5 PCs) and a base model containing only the covariates.

### Multi-trait polygenic score construction

To leverage pleiotropic effects, cross-trait PRSs were generated using the PRSmix+ tool,^31^ building upon initial trait-specific PRSs calculated with PRSice-2.^30^ The first step involved using PRSmix+ to harmonize the SNP effect sizes of the single-trait PRSs to a consistent risk allele. The UKB-AFR dataset was designated as the target cohort for training and testing these multi-trait PRSs, to predict binary lipid phenotypes. Participants in the UKB-AFR cohort were classified into binary high and low lipid groups based on the National Cholesterol Education Program (NCEP) Adult Treatment Panel III (ATP III) guidelines.^32^ ndividual lipid traits were dichotomized as follows: high total cholesterol (TC), ≥240 mg/dL (≥6.2 mmol/L); high low-density lipoprotein cholesterol (LDL-C), >130 mg/dL (>3.4 mmol/L); low high-density lipoprotein cholesterol (HDL-C), <40 mg/dL (<1.0 mmol/L); and high triglycerides (TG), ≥150 mg/dL (≥1.7 mmol/L). Dyslipidemia was defined as meeting any one or more of these criteria, that is, high TC and/or high LDL-C and/or low HDL-C and/or high TG. The target cohort was then partitioned into a training set (75%) and a testing set (25%). PRSmix+ first selected trait-specific PRSs based on their estimated predictive power and prediction-accuracy variance. An Elastic Net model was then fitted to the retained PRSs in the training dataset.^31^ This process estimated the mixing weights for the individual PRSs, which were subsequently used to adjust the per-allele effect sizes from each trait-specific PRS. The final per-allele effect sizes were determined as the weighted sum of the SNP effects across the single scores. Finally, the re-estimated per-allele effect sizes were evaluated in the testing dataset. The performance was assessed by their accuracy in predicting the binary phenotypes: High TC, High LDL-C, Low HDL-C, High TG, and Dyslipidemia. Prediction accuracy (R²) was reported as the incremental R², which is defined as the difference in R² between a model that includes the PRS along with covariates (age, age-squared, sex, and 5PCs) and a base model containing only the covariates.

## Results

### Characteristics of study populations

**Table 1** summarizes the characteristics of participants in the ACCME, AWI-Gen, and UGR. The ACCME cohort was composed entirely of female participants (N = 10,872; 100%), whereas the AWI-Gen and UGR cohorts included both sexes, with a slight female majority at 55.1% (N = 5,356) and 56.7% (N = 2,693), respectively. The mean age of participants was highest in the AWI-Gen group at 51.5 years (SD = 7.9), followed by the ACCME cohort with a mean age of 37.9 years (SD = 9.7). While the UGR cohort was the youngest on average at 34.2 years (SD = 18.2).

**Table 1.** Participants characteristics in the discovery cohorts: ACCME, AWI-Gen, and UGR.

| **Variable** | **ACCME<br>Mean (SD)/N (percentage)** | **AWI-Gen<br>Mean (SD)/N (percentage)** | **UGR<br>Mean (SD)/N (percentage)** |
|---|---|---|---|
| **N total** | 10,872 | 9,712 | 4,746 |
| **Sex** |  |  |  |
| **Female** | 10,872 (100.0%) | 5,356 (55.1%) | 2,693 (56.7%) |
| **Male** | 0 (0.0%) | 4,356 (44.9%) | 2,043 (43.3%) |
| **Age, y** | 37.9 (9.7) | 51.5 (7.9) | 34.2 (18.2) |
| **HDL-C, mmol/L** | 0.84 (0.42) | 1.20 (0.42) | 1.02 (0.39) |
| **LDL-C, mmol/L** | 3.12 (1.25) | 2.36 (1.00) | 2.05 (0.75) |
| **Total cholesterol, mmol/L** | 4.46 (1.49) | 3.89 (1.13) | 3.60 (0.97) |
| **Triglycerides, mmol/L** | 1.09 (0.52) | 0.92 (0.52) | 1.17 (0.56) |

Descriptively, lipid concentrations also differed across cohorts. Mean total cholesterol was highest in ACCME (4.46 ± 1.49 mmol/L), followed by AWI-Gen (3.89 ± 1.13 mmol/L) and UGR (3.60 ± 0.97 mmol/L). Similar to total cholesterol, mean LDL-C was highest in the ACCME group (3.12 ± 1.25 mmol/L) compared to AWI-Gen (2.36 ± 1.00 mmol/L) and UGR (2.05 ± 0.75 mmol/L). The highest mean HDL-C levels at 1.20 ± 0.42 mmol/L were found in the AWI-Gen cohort, with the lowest levels observed in ACCME at 0.84 ± 0.42mmol/L. Mean triglyceride levels were highest in the UGR cohort (1.17 ± 0.56 mmol/ L), followed by ACCME (1.09 ± 0.52 mmol/L) and AWI-Gen (0.92 ± 0.52 mmol/L)

The UKB-AFR test and validation cohorts had similar baseline characteristics (**Table 2**). Sex distribution was identical, with males comprising approximately 57% of participants (n = 2,910 vs n = 958) and females 43% (n = 2,152 vs n = 730). Mean age was similar across sets (52.5 ± 8.0 years in the test set and 52.3 ± 8.1 years in the validation set). Lipid profiles were also highly consistent, with comparable levels of total cholesterol (5.24 ± 1.10 vs 5.22 ± 1.08 mmol/L), LDL-C (3.26 ± 0.84 vs 3.25 ± 0.82 mmol/L), HDL-C (1.44 ± 0.36 vs 1.43 ± 0.37 mmol/L), and triglycerides (1.21 ± 0.74 vs 1.20 ± 0.72 mmol/L).

**Table 2.**
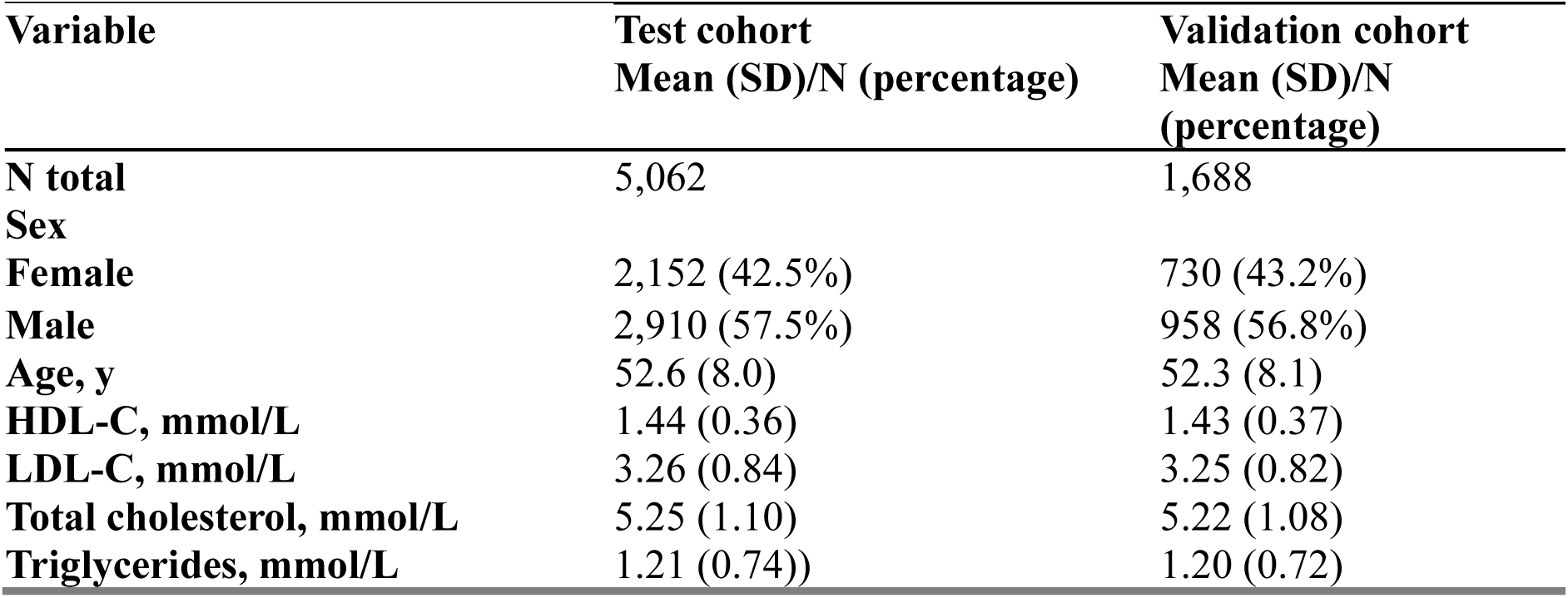
Characteristics of the participants in the UKB African target cohort.

| **Variable** | **Test cohort<br>Mean (SD)/N (percentage)** | **Validation cohort<br>Mean (SD)/N (percentage)** |
|---|---|---|
| **N total** | 5,062 | 1,688 |
| **Sex** |  |  |
| **Female** | 2,152 (42.5%) | 730 (43.2%) |
| **Male** | 2,910 (57.5%) | 958 (56.8%) |
| **Age, y** | 52.6 (8.0) | 52.3 (8.1) |
| **HDL-C, mmol/L** | 1.44 (0.36) | 1.43 (0.37) |
| **LDL-C, mmol/L** | 3.26 (0.84) | 3.25 (0.82) |
| **Total cholesterol, mmol/L** | 5.25 (1.10) | 5.22 (1.08) |
| **Triglycerides, mmol/L** | 1.21 (0.74)) | 1.20 (0.72) |

### Single-trait PRS

Following the individual GWAS, a meta-analysis was conducted for each trait: HDL-C, LDL-C, TC and TG. This increased statistical power and facilitated the identification of loci common across the data sets. The top 20 loci from both the individual GWAS and the meta-analyses are detailed in **Supplementary Tables 1-4**. The meta-analysis results then served as the discovery data for generating trait-specific PRSs using the PRSice-2 tool. The performance of these PRS models was fine-tuned and initially assessed using the UKB-AFR Test cohort. Subsequently, the best-performing PRSs were validated using the UKB-AFR Validation cohort. In the held-out UKB-AFR validation cohort, all four trait-specific PRSs were significantly associated with their corresponding lipid traits with the most predictive power observed for LDL-C and TC **(Table 3** and **Figure 2).** The most effective PRSs were consistently obtained for all four lipid phenotypes when using a genome-wide significance threshold (P < 5 x 10-8) for SNP Inclusion. The PRS for LDL-C showed the highest predictive power, with a PRS R² of 0.083. This association was highly significant (P = 3.67 x 10-32) and was based on the inclusion of 62 SNPs. The TC PRS utilized 29 SNPs and explained 7.2% of the phenotypic variance (PRS R²= 0.072). For HDL-C, the PRS included 50 SNPs with the specific contribution of the PRS being 4.5% (PRS R² = 0.045; P = 1.19 x 10-18). The TG PRS, consisting of 18 SNPs, showed the lowest PRS R² of 0.03410 (P = 1.37 x 10-14).

**Figure 2.**
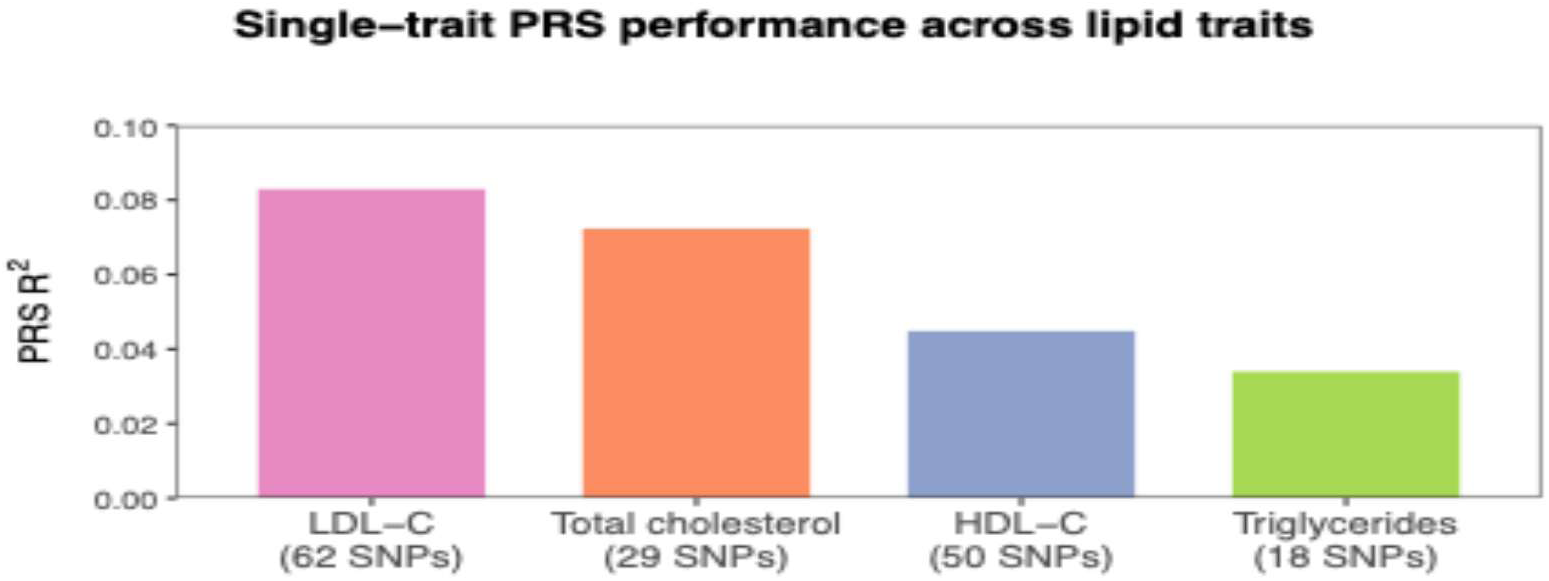
A bar plot showing the best performing single trait PRS performance by PRSice-2. The X-axis represents the lipid traits: LDL-C, TC, HDL-C and TG while the Y-axis represents the Incremental R^2^.

**Table 3.** Single-trait PRSs by PRSice-2

| **Phenotype** | **Threshold** | **PRS R<sup>2</sup>** | **Coefficient** | **Standard Error** | **P** | **Number of SNPs** |
|---|---|---|---|---|---|---|
| **Total cholesterol** | 5E-08 | 0.0723620 | 49.7778 | 4.40807 | 1.66277E-28 | 29 |
| **HDL-C** | 5E-08 | 0.0448520 | 26.4905 | 2.96508 | 1.18531E-18 | 50 |
| **LDL-C** | 5E-08 | 0.0829533 | 55.5328 | 4.60113 | 3.67212E-32 | 62 |
| **Triglyceride** | 5E-08 | 0.0339715 | 28.6312 | 3.68388 | 1.37263E-14 | 18 |

### Multi-trait PRS

Dyslipidemia case definitions in the UKB-AFR cohort are summarized in **Table 4**, including thresholds for high TC, high LDL-C, low HDL-C, and TG. While the comparative predictive performance of polygenic risk scores (PRS) for dyslipidemia is presented in **Table 5** **and** **Figure 3**. The Multi-lipid PRS, demonstrated the greatest predictive power, accounting for the highest proportion of phenotypic variance with an R² of 0.076 (95% CI: 0.047–0.104; P = 2.11 x 10-7) Among the single-trait scores, the TC PRS was the most effective, achieving an R² of 0.061 (95% CI: 0.035–0.087; P = 4.18 x 10-6). This was followed by the LDL-C PRS, which yielded an R² of 0.049 (95% CI: 0.025–0.072; P = 5.11 x 10-5). The remaining single-trait scores showed limited utility: the TG PRS had low predictive power (R² = 0.014; 95% CI: 0.001–0.027; P = 0.039), and the HDL-C PRS showed no significant association with dyslipidemia (R² = 0.003; 95% CI: -0.003- 0.009; P = 0.347). The multi-trait genetic model resulted in a 24.59% improvement in predictive performance compared to the best single-trait score (TC-specific PRS).

**Figure 3.**
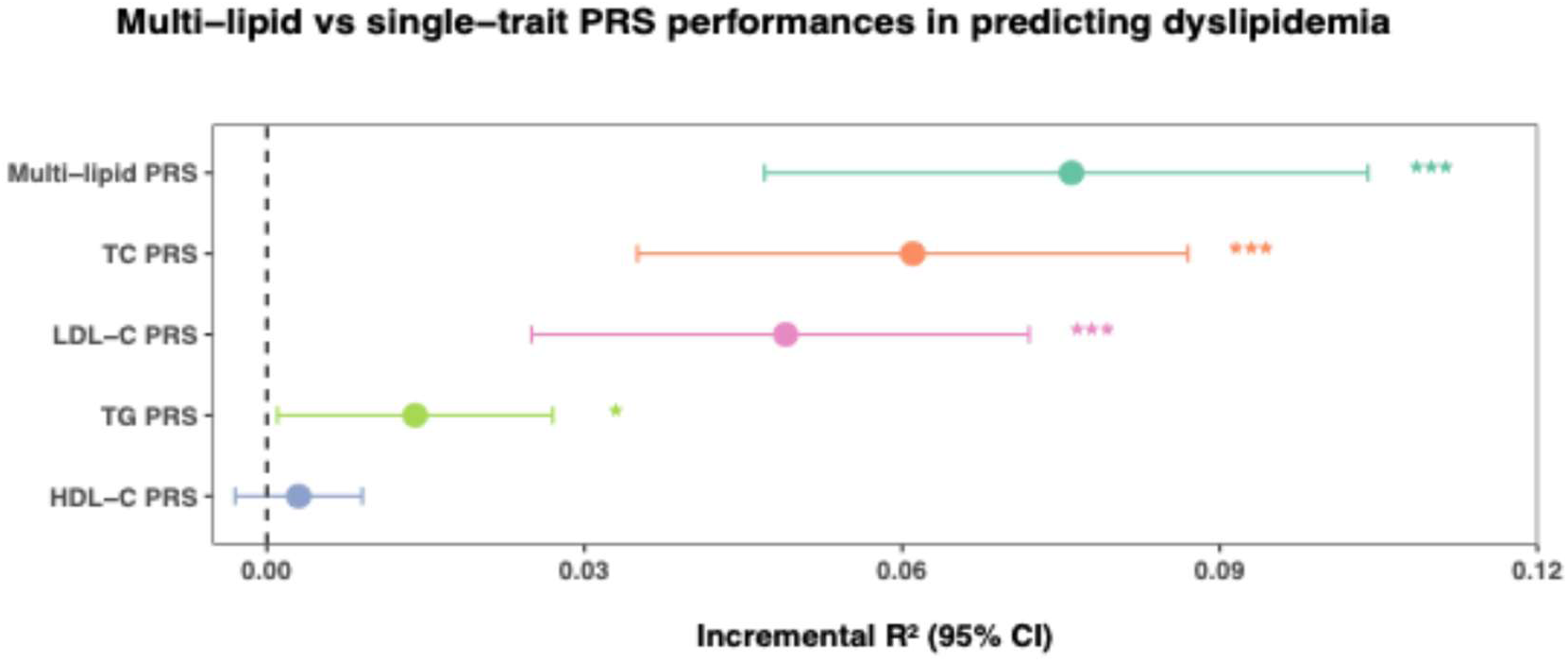
A forest plot showing the comparative performance of Multi-lipid-PRS vs Single-trait PRS in predicting dyslipidemia. The X-axis represents the Incremental R2, while the Y axis represents the Lipid trait PRS: Multi-lipid, TC, LDL-C, TG and HDL-C PRS

**Figure 4.**
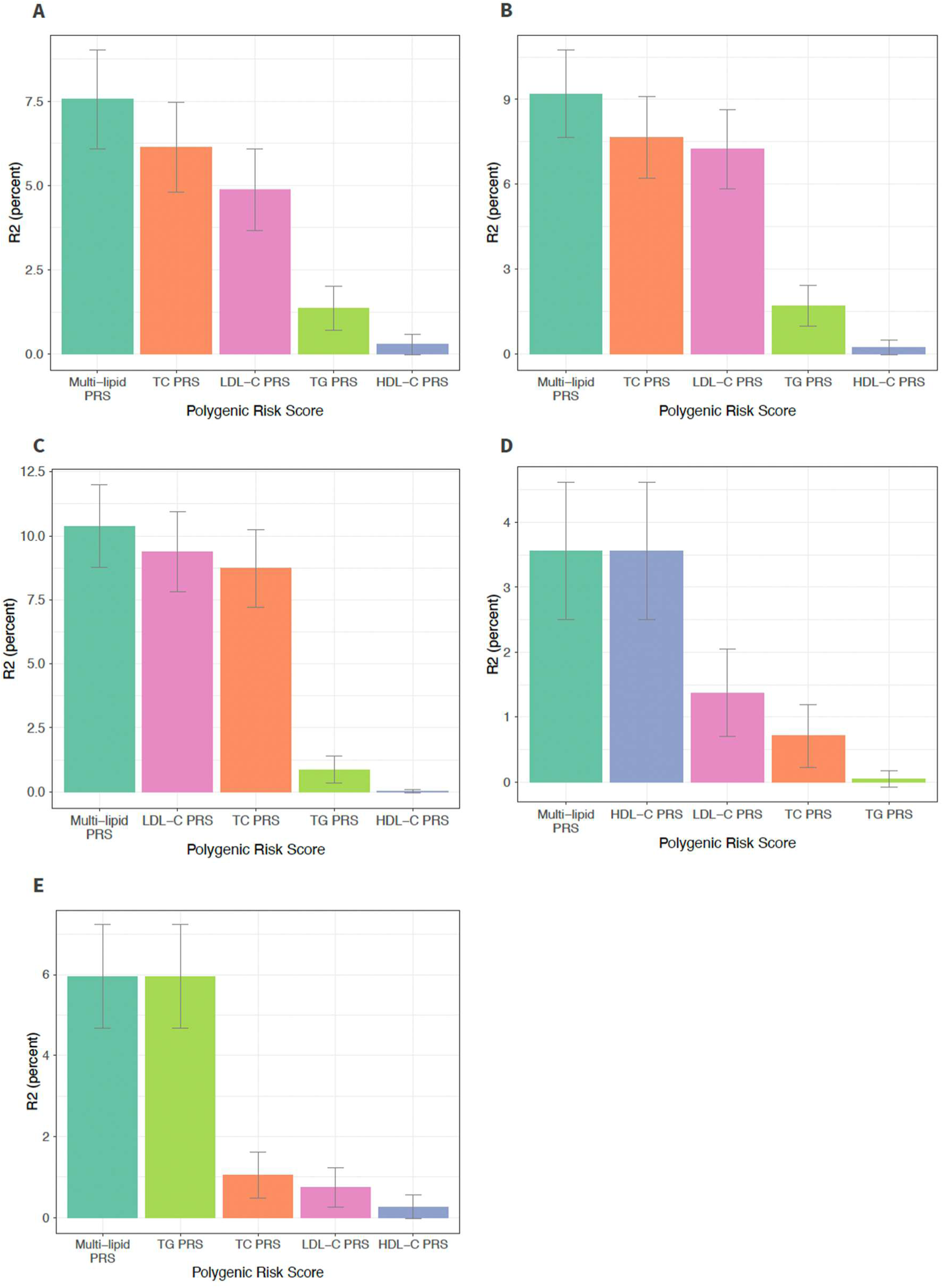
Comparison of the PRS predictive performance for dyslipidemia (A), high total cholesterol (B), high LDL cholesterol (C), low HDL cholesterol (D) and high triglycerides (E) phenotypes.

**Table 4.**
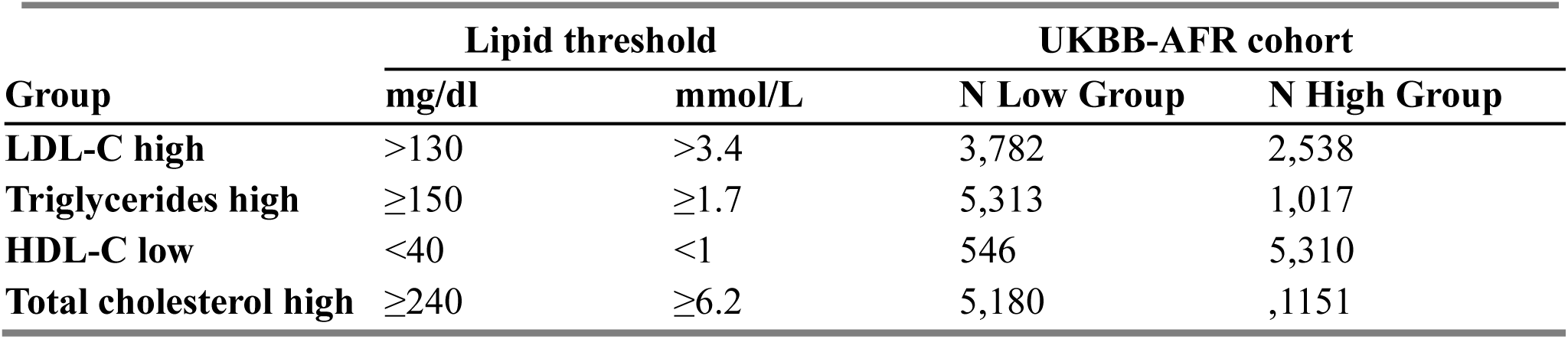
Dyslipidemia group definitions and participant count in the UKB-AFR cohort

|  | **Lipid threshold** |  | **UKBB-AFR cohort** |  |
| **Group** | **mg/dl** | **mmol/L** | **N Low Group** | **N High Group** |
|---|---|---|---|---|
| **LDL-C high** | >130 | >3.4 | 3,782 | 2,538 |
| **Triglycerides high** | ≥150 | ≥1.7 | 5,313 | 1,017 |
| **HDL-C low** | <40 | <1 | 546 | 5,310 |
| **Total cholesterol high** | ≥240 | ≥6.2 | 5,180 | ,1151 |

**Table 5:** Comparison of Multi-Trait and Single-Trait PRSs in predicting Dyslipidemia

| **PRS** | **R<sup>2</sup> (95% CI)** | **P-value** |
|---|---|---|
| **Multi-lipid PRS** | 0.076 (0.047-0.104) | 2.11E-07 |
| **TC PRS** | 0.061 (0.035-0.087) | 4.18E-06 |
| **LDL-C PRS** | 0.049 (0.025-0.072) | 5.11E-05 |
| **TG PRS** | 0.014 (0.001-0.027) | 0.038611 |
| **HDL-C PRS** | 0.003 (-0.003-0.009) | 0.346778 |

The integrated multi-trait approach yielded a higher observed R² for predicting High TC than single-trait scores (**Table 6**), mirroring the findings for dyslipidemia. The Multi-lipid Polygenic Risk Score (PRS) demonstrated the best predictive accuracy, achieving the highest R² of 0.092 (95 %CI: 0.062–0.122) and the strongest statistical significance (P = 2.51 x 10-9). This combined multi-trait PRS showed a 19.48% improvement in prediction accuracy when compared to the single-trait TC PRS (R² = 0.077; P-value 8.95 x 10-8). In contrast, scores derived from the other individual lipid fractions, TG and HDL-C, exhibited considerably lower predictive power for high TC (R² = 0.017 and R² = 0.002, respectively). The TC and LDL-C PRSs showed predictive value for high TC, while combining multiple lipid-related genetic signals in a multi-trait model yielded a higher observed R².

**Table 6:** Comparison of Multi-Trait and Single-Trait PRSs in predicting high total cholesterol (TC).

| **PRS** | **R<sup>2</sup> (95% CI)** | **P-value** |
|---|---|---|
| **Multi-lipid PRS** | 0.092 (0.062-0.122) | 2.51E-09 |
| **TC PRS** | 0.077 (0.048-0.105) | 8.95E-08 |
| **LDL-C PRS** | 0.072 (0.045-0.1) | 2.28E-07 |
| **TG PRS** | 0.017 (0.003-0.031) | 0.017721 |
| **HDL-C PRS** | 0.002 (-0.003-0.007) | 0.396627 |

The Multi-lipid PRS demonstrated its strongest predictive capability for the High LDL-C phenotype, achieving an absolute predictive power of R² = 0.104 (95% CI: 0.072–0.136). This represented a 10.64% improvement compared to the single-trait LDL-C PRS (R² = 0.094). In contrast, the Multi-lipid PRS did not enhance prediction for the Low HDL-C (R² = 0.036) or High TG (R² = 0.06) phenotypes. For both of these traits, the multi-trait model’s performance was identical to that of the respective single-trait HDL-C and TG PRSs. The comparative performance between the Multi-lipid PRS and the best-performing single-trait PRSs across all five lipid-related phenotypes is summarized in **Table 7** and **Figure 2**

**Table 7:**
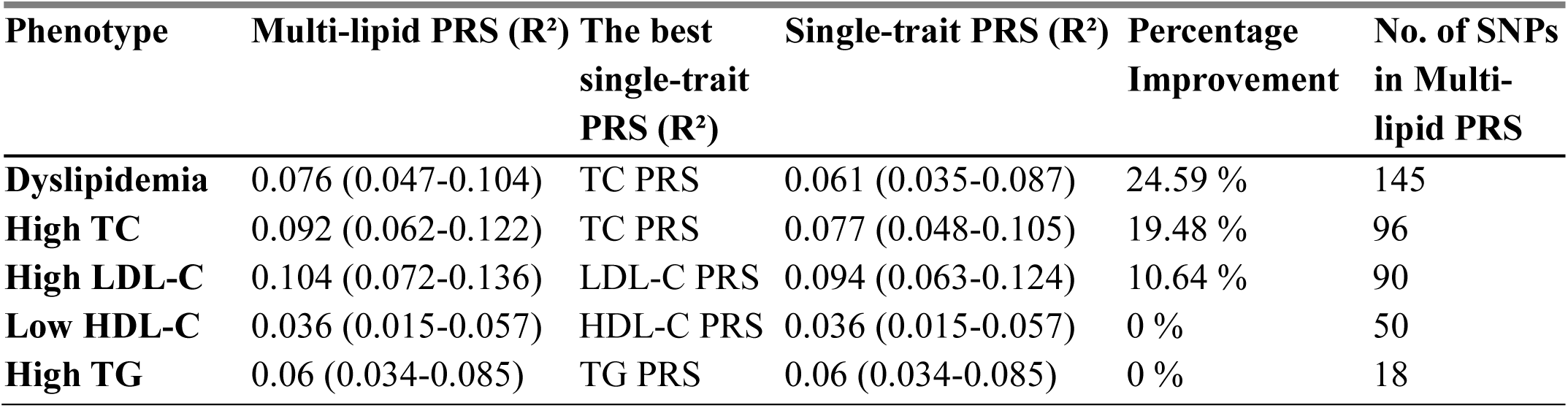
Comparison of the multi-trait PRS performances across the five lipid-related phenotypes

## Discussion

In this study, we demonstrate that integrating pleiotropic genetic effects across lipid traits through a multi-trait polygenic risk score improves genomic prediction of dyslipidemia in individuals of African ancestry compared with conventional single-trait lipid PRS. The multi-lipid PRS explained 7.6% of the phenotypic variance in dyslipidemia, representing a 24.6% relative improvement over the best-performing single-trait PRS based on total cholesterol. Although the absolute variance explained remains limited (7.6%), this improvement provides empirical support for pleiotropy-informed approaches as a strategy to enhance dyslipidemia risk prediction in populations that have historically been underrepresented in genomic research.^8,11,15^

The observed gain in predictive performance is consistent with the shared genetic architecture of lipid traits, as HDL-C, LDL-C, TG, and TC are genetically correlated, and many lipid-associated loci exert pleiotropic effects across multiple lipid fractions.^17–19^ Large-scale genome-wide association studies have consistently demonstrated overlap in genetic determinants of lipid traits, indicating that single-trait PRS capture only a subset of the genetic signal relevant to dyslipidemia.^17,20^ By jointly modeling correlated lipid traits, the multi-trait PRS leveraged complementary genetic information that is not fully exploited by trait-specific scores, resulting in improved discrimination for clinically defined dyslipidemia.

Among the single-trait models, PRS for total cholesterol and LDL-C showed the strongest associations with dyslipidemia, whereas the triglyceride PRS exhibited limited predictive power and the HDL-C PRS was not significantly associated with dyslipidemia. This pattern is consistent with the central role of LDL-C and total cholesterol in dyslipidemia classification under NCEP ATP III criteria^4^ and with prior evidence indicating that LDL-C–related pathways are primary drivers of atherogenic lipid profiles.^33,34^ The minimal contribution of HDL-C PRS aligns with Mendelian randomization studies reporting weaker or context-dependent causal effects of HDL-C on cardiometabolic outcomes.^35,36^ Notably, the multi-trait PRS did not simply reflect dominance of a single lipid fraction but combined trait-specific signals in a manner that optimized prediction of the composite dyslipidemia phenotype.

The performance of both single-trait and multi-trait PRS observed in this study is broadly consistent with prior reports while highlighting persistent ancestry-related disparities in genomic prediction.^11,37^ In predominantly European-ancestry populations, single-trait PRS for lipid phenotypes typically explain between 5% and 15% of trait variance. For example, Teslovich et al. (2010) report approximately 12.4% of variance in total cholesterol, 12.2% in LDL-C, 12.1% in HDL-C, and 9.6% in triglycerides.^17^ In contrast, PRS performance in African-ancestry populations has been consistently lower and more heterogeneous, with R² values of 1.0–8.0% even when ancestry-aligned discovery genome-wide association studies are used.^10,13,14^ This disparity persists despite ancestry-matched discovery data, suggesting that biological factors including differences in linkage disequilibrium architecture, allelic heterogeneity, and population-specific rare variants alongside non-genetic determinants, fundamentally limit single-ancestry PRS transferability.

Multi-trait PRS approaches have demonstrated larger absolute gains in European and East Asian populations, particularly when combining lipid traits or integrating lipid PRS with other cardiometabolic risk factors.^11,20^ Although the relative improvement observed in our study is comparable in magnitude, the lower absolute performance likely reflects ongoing limitations related to African-ancestry discovery sample size, genetic heterogeneity, and differences in linkage disequilibrium structure.^11,37^ Notably, most prior multi-trait PRS studies have focused on predicting individual lipid traits or downstream cardiovascular outcomes rather than clinically defined dyslipidemia as a composite phenotype.^8,20,38^ Our study uniquely leverages multi-trait PRS to predict a clinically-actionable composite phenotype (NCEP ATP III dyslipidemia definition) rather than individual lipid fractions, offering more direct clinical relevance.

Several factors likely contribute to the PRS performance observed in our study. First, the combined discovery sample 25,330 remains small compared with those of large European-ancestry lipid GWAS, limiting the precision of effect size estimates.^39^ Also, differences in genetic background and environmental exposures between discovery cohorts and the UK Biobank African-ancestry target cohort may further attenuate predictive accuracy.^12^ in addition, dyslipidemia is also influenced by non-genetic factors such as diet, physical activity, and socioeconomic context, which are not captured by PRS and may vary substantially across populations.^14,40^

Despite these setbacks, the relative improvement achieved with our multi-trait PRS highlights the value of pleiotropy-informed modeling as a pragmatic strategy to enhance dyslipidemia risk prediction when discovery sample sizes are constrained. Similar approaches have improved prediction of cardiometabolic traits in other populations, and our findings demonstrate that measurable gains are achievable in African-ancestry cohorts using ancestry-aligned genomic data.^13,14^ The framework evaluated here may also be relevant to other cardiometabolic phenotypes with correlated genetic architecture, including hypertension, obesity, metabolic syndrome, and type 2 diabetes. Prior studies in African-ancestry populations have evaluated polygenic scores across several cardiometabolic outcomes and reported improved prediction when related trait scores were combined in some settings.^12,14^ More generally, multi-trait PRS methods that borrow information across genetically correlated traits may improve prediction, although the magnitude of benefit depends on the genetic correlation structure, ancestry, phenotype definitions, discovery sample size, and sample overlap.^41^

From a clinical and public health perspective, the utility of PRS for dyslipidemia will depend on their incremental value beyond conventional lipid measurements and established risk factors. Although genetic information is available early in life and is not altered by subsequent behavior, its contribution to dyslipidemia risk is influenced by behavioral, environmental, and clinical factors. Therefore, PRS may support earlier risk stratification but should be interpreted alongside conventional lipid measurements and established risk factors. PRS-informed screening could prioritize intensive lipid assessment and preventive intervention in high-risk African-ancestry youth, an underserved population with a rising cardiovascular disease burden. However, clinical implementation requires prospective validation demonstrating that PRS-guided screening meaningfully improves lipid control and reduces incident cardiovascular events compared with standard lipid assessment alone, particularly within diverse African-ancestry populations.

This study has limitations. Dyslipidemia was defined using ATP III thresholds. Although these thresholds provide a standardized clinical definition, they may not fully reflect population-specific lipid distributions in African-ancestry populations. The HDL-C groups were particularly imbalanced, with only 546 participants meeting low HDL-C criterion. The standard threshold of <40 mg/dL, derived largely from European-ancestry populations, identified relatively few cases in this cohort, which had generally higher HDL-C concentrations. Lipid lowering medications may have influenced measured lipid concentration, potentially affecting dyslipidemia classification and PRS performance estimates. The extent of these effects was not assessed. In addition, longitudinal outcome data were not available to assess the prediction of incident dyslipidemia or downstream clinical events. Finally, we did not evaluate more complex PRS approaches incorporating functional annotation which may further improve predictive performance.

Future studies should prioritize equitable genomic research by: (1) expanding African-ancestry lipid GWAS through collaborative, community-engaged efforts in sub-Saharan Africa and African diaspora populations; (2) developing ancestry-specific PRS that account for population-specific LD architecture and rare variants; and (3) conducting prospective validation in diverse cohorts to establish clinical utility. Prospective studies should also evaluate functional annotations and other ancestry-aware approaches, as previous studies suggest that these strategies can improve polygenic prediction, although the magnitude of improvement varies by trait, method, and population.^42,43^

In conclusion, the multi-lipid PRS explained 7.6% of the variance in clinically defined dyslipidemia and improved prediction by 24.6% compared with the best-performing single-trait PRS. Improvements were observed for dyslipidemia, high TC, and high LDL-C, but not for low HDL-C or high TG. These findings support continued development of multi-trait modeling as a phenotype-specific strategy for dyslipidemia prediction in African-ancestry populations.

### Ethics Statement

All contributing studies obtained ethical approval from their respective institutional review boards, and all participants provided informed consent. This study used de-identified secondary data and did not involve direct participant contact. Analyses of UK Biobank data were conducted under an approved application in accordance with established ethical guidelines. No additional ethical approval was required.

## Data Availability

Individual-level data and genome wide summary statistics from the ACCME, AWI-Gen, and Uganda Genome Resource (UGR) cohorts are governed by the ethical approvals, participant consent provisions, and data-use agreements of the respective studies and are not available through unrestricted public access. Qualified researchers may request access through the relevant study data-access committees, subject to review and approval. UK Biobank data are available to approved researchers through the UK Biobank research platform. (https://www.ukbiobank.ac.uk).

## Acknowledgements

We are grateful to the participants, volunteers, and researchers whose contributions made this study possible. We acknowledge the investigators and participants of the CARDINAL study, part of the Polygenic Risk Methods Development (PRIMED) Consortium, for their valuable contributions. We also acknowledge the participants and investigators of the ACCME, AWI-Gen, and Uganda Genome Resource (UGR) studies. This research was conducted using the UK Biobank Resource under an approved application, and we acknowledge the participants and investigators of the UK Biobank study.

## Sources of Funding

This work was supported by the National Institutes of Health, National Human Genome Research Institute [grant number U01HG011717] (Comprehensive Polygenic Risk Profiling Across Multiple Health Outcomes (CARDINAL)); and the National Institutes of Health, National Heart, Lung, and Blood Institute [grant number R03HL172139] (Leveraging pleiotropy to develop polygenic risk scores for cardiometabolic diseases). The funders had no role in study design, analysis, interpretation, manuscript preparation, or the decision to submit for publication.

## Disclosures

The authors declare no competing interests.

## Notes

### Competing Interest Statement

The authors have declared no competing interest.

### Author Declarations

No additional ethical approval was required for this secondary analysis of de-identified data. Ethical approval and informed consent were obtained by the original contributing studies.

